# Assessing levels of circulating tumor genome in gynecological cancers

**DOI:** 10.64898/2026.12.14.26368994

**Authors:** Jude Kendall, Andrea B. Moffitt, Joan Alexander, Asya Stepansky, Zihua Wang, Nissim Ranade, Michael Ronemus, Kersten Rothnie, Matthew A. Moss, Craig Podszus, B Lakshmi, Arvind Rishi, Alexander Krasnitz, Dan Levy, Marina Frimer, Gary L. Goldberg, Michael Wigler

## Abstract

Accurate interpretation of low levels of circulating tumor DNA (ctDNA) requires separating true tumor signal from stochastic sampling and sequence context-dependent errors. We measured circulating cell-free tumor DNA (ctDNA) in patients with ovarian and endometrial cancers, sampling blood just before (46 patients) and several weeks after (14 patients) surgery using multiplex accurate sensitive quantitation (MASQ). Patients had up to a three-year clinical follow-up. Using ∼30 variant loci per patient, genome counts spanned three orders of magnitude. Positive counts were detected in preoperative plasma samples from 36 patients, but did not show any clear prognostic significance. The remaining 10 patients had no detectable signal, and all had very favorable outcomes. ctDNA diminished following surgery in about half of cases but was largely still detectable, and even increased in one case. To explain these findings, we propose that ctDNA often arises from largely asymptomatic shedding of cancer cells which persist in the body, and this may account for some of the signal in blood even prior to removal of primary tumors. To achieve greater clinical utility, at least ten-fold higher sensitivity would be needed, and we provide a pathway to achieving that.

## Background

Circulating tumor DNA (ctDNA) shed into the bloodstream by cancer cells represents a promising non-invasive biomarker for both early detection and longitudinal monitoring of malignancies^1^. Despite substantial progress in ctDNA analysis for hematologic malignancies and select solid tumors^2–4^, the performance characteristics required of an assay to detect early-stage disease or minimal residual disease remain incompletely defined. This uncertainty is particularly evident in gynecologic cancers, where published ctDNA approaches vary widely in their sensitivities, error rates, and clinical scenarios evaluated^5,6^.

Cell-free DNA (cfDNA) originates from both normal and malignant cells and can be detected in a variety of biofluids including blood, urine, and ascitic fluid^7,8^. While many clinical assays for cfDNA now exist—including FDA-approved panels such as Guardant360, FoundationOne Liquid CDx, and Resolution ctDx FIRST—most have limited sensitivity for detecting low levels of ctDNA, particularly in early-stage disease or following surgical resection^9^. Recent tumor-informed personalized approaches such as Signatera have demonstrated utility for minimal residual disease (MRD) detection in colorectal, breast, and lung cancers^3,4,10^, but their performance in gynecologic malignancies is less well-characterized^11–16^. Published reports on ctDNA detection in endometrial and ovarian cancers suggest variable detection rates (30–95%) and heterogeneous assay sensitivity^5,17,18^.

In general, many of the published methods or commercially available kits are complex or poorly documented or both, with limited dynamic range, and provide little in the way of rigorous statistical analysis of error that would be needed in assessing individuals with cancer and their longitudinal trajectory. To address this we sought to bring to the problem a method that we understood well, one that had a statistical framework for error analysis and a huge dynamic range. The method MASQ (Multiplex Accurate Sensitive Quantitation) is based on varietal tagging of original strand DNA molecules, allowing multiple independent reads to be traced back to their common single stranded original template molecule^19^. We developed MASQ to detect neoplastic cells in blood and applied it to detecting relapse in patients with acute myeloblastic leukemia (AML). We show here that MASQ works as well for detecting tumor variants in cell free DNA in blood as it does for cells, with statistical robustness and a larger dynamic range than we find elsewhere in the literature.

We aimed to evaluate several central questions. What level of sensitivity is required to detect cancer in individuals with early-stage disease? Do levels change upon surgery? Can the results be clinically useful? To address these questions, we applied MASQ to a cohort of 46 patients with gynecologic cancers, primarily endometrial and ovarian, using ∼30 patient cancer specific variant loci per patient.

Our findings show that ctDNA is detectable in the majority of pre-treatment samples, but in those patients we found no correlation between the level of signal and the clinical outcome. However, patients with no detectable signal in blood had highly favorable outcomes. Levels drop in the weeks following surgery in many but not all cases, apparently without clinical significance. The persistence of signal following surgery suggests to us that disseminated disease is common and therefore might sometimes be the source of signal prior to surgery as well.

Our current sensitivity, while an improvement, is insufficient for robust clinical application in gynecological cancers. Nonetheless, because the sources of error and limitations on yield are well-understood with our method, we propose a path forward for improving assay performance to meet those needs.

## Methods

### Patient Enrollment and Sample Collection

Patients undergoing surgery for gynecologic malignancy at Northwell Health were prospectively enrolled under an IRB-approved protocol. Peripheral blood was collected preoperatively into Streck Cell-Free DNA BCT tubes, maintained at room temperature, and processed within 48 hours. For 2 endometrial cancer cases (ENCA_NWH_065, ENCA_NWH_068), blood was collected intraoperatively. Urine was collected either preoperatively or intraoperatively into sterile containers pre-filled with a urine preservation buffer (10 mM Tris-HCl–40 mM EDTA pH 8.0). Primary tumor and distal normal tissue samples were collected intraoperatively and transferred to the laboratory either as fresh tissue in preservation media or snap-frozen on dry ice. In a subset of patients, follow-up blood samples were obtained post-surgery. Sample and patient IDs were not known to anyone outside the research group.

### Sample Processing and DNA Extraction

Peripheral blood was fractionated by density gradient centrifugation using Ficoll-Paque Plus. The plasma layer was collected and stored at –80 °C, and the PBMC fraction was harvested, washed with PBS, and resuspended in PBS/EDTA supplemented with 0.5% BSA. Cell numbers were determined by trypan blue exclusion and PBMCs were subsequently prepared for cryopreservation.

A subset of PBMCs were enriched for EpCAM positive or CD45-negative cells using one of three approaches. In the first, positive selection was performed with anti-human CD326 (EpCAM) MicroBeads (Miltenyi Biotec). For the second, negative selection was performed using anti-human CD45 MicroBeads (Miltenyi Biotec). Using the third method, a two-step enrichment was applied: CD45+ leukocytes were first depleted using the RosetteSep CD45 Depletion Cocktail (Stemcell Technologies), then followed by positive selection of EpCAM+ cells using CD326 MicroBeads (Miltenyi Biotec). DNA from the PBMCs and the enriched cells was isolated using the DNeasy Blood & Tissue Kit (Qiagen). Genomic DNA was quantified and assessed for purity by Nanodrop 2000 spectrophotometer (260/280 nm).

For isolation of cfDNA, the plasma was thawed and underwent a double-spin centrifugation step (1,600 × g for 10 min at 4°C, followed by 16,000 × g for 10 min at 4°C) and the supernatant was processed using the MagMAX Cell-Free DNA Isolation Kit (Applied Biosystems) per the manufacturer’s instructions. The purified cfDNA was quantified using the NanoDrop 2000 spectrophotometer and/or the Agilent TapeStation 4200 with the Cell-Free DNA ScreenTape assay.

Urine samples (10–120 mL) were thawed to room temperature, centrifuged at 1,000 × g for 10 min at 4°C, followed by 16,000 × g for 10 min at 4°C to remove cellular debris. Urinary cell-free (ucf) DNA isolation was performed using a resin-based method^30^ (Q Sepharose Fast Flow) to preconcentrate the DNA followed by desalting on a silica spin column. Following the extraction, the DNA underwent a double-sided size selection using AMPure XP beads to separate low and high molecular weight fractions. ucf DNA was eluted in 25–30 µL of elution buffer. The purified DNA fractions were quantified using the NanoDrop 2000 spectrophotometer and/or the Agilent TapeStation 4200 with the Cell-Free DNA ScreenTape and the Genomic DNA ScreenTape assays.

Primary tumor and distal normal tissue samples were pulverized in liquid nitrogen (LN2) using sterile, LN2-cooled mortars and pestles to maintain low temperature and prevent heating. Samples were ground into a fine powder, collected with sterile LN2-cooled spatulas, and transferred into sterile DNA LoBind tubes. Tubes were equilibrated on dry ice before sealing and stored at –80 °C. Separate sterile mortars and pestles were used for each sample to prevent cross-contamination. Genomic DNA from pulverized tissue was extracted using Qiagen’s DNeasy Blood & Tissue Kit., following manufacturer protocols. Genomic DNA was quantified and assessed for purity by Nanodrop 2000 spectrophotometer (260/280 nm).

### Whole genome sequencing library preparation

DNA isolated from primary tumor and matched normal PBMCs underwent whole genome sequencing following standard library preparation. Paired-end sequencing was performed on an Illumina NovaSeq to a mean coverage of 60X for tumor and 30X for normal.

### MASQ library preparation

Targeted sequencing libraries were generated using the MASQ protocol as previously described^19^. Genomic DNA was fragmented using patient-specific restriction enzyme combinations. Unique molecular varietal tags and a universal primer were added to DNA fragments during a guided extension step using locus-specific oligos. These tags enabled downstream consensus calling to suppress sequencing errors and accurately count unique molecules. The tagged templates underwent multiple rounds of linear amplification with a biotinylated primer, followed by streptavidin bead-based selection. This was followed by exponential PCR using the universal primer and a set of locus-specific primers to enrich for target sequences. Genomic DNA MASQ libraries used 15 cycles of exponential PCR; cfDNA libraries used 21 cycles. The resulting libraries were purified and prepared for paired-end sequencing on an Illumina platform. Libraries were pooled and sequenced on the Illumina MiSeq or NovaSeq to achieve a median depth of at least 5 reads per template.

### WGS processing and variant selection

Sequencing reads were aligned to the hg19 human reference genome using BWA mem, and PCR duplicates were marked with Picard. Somatic single nucleotide variants (SNVs) were identified using Mutect2, with filters applied for sequencing quality and read support. This candidate variant list was processed through our MASQ primer design software that designs a personalized MASQ panel. Selection of loci included uniqueness of surrounding sequence, and proximity to restriction enzyme cut sites. Fragment size was targeted to be between 80 and 120 nucleotides.

### Analysis of MASQ data

#### MASQ data processing

Raw reads were processed using a custom pipeline that includes demultiplexing, assignment of reads to target loci, varietal tag collapsing, and filtering of low-quality reads and machine artifacts. Positions with germline SNVs or high frequency mosaicism (or other high frequency error) were flagged and removed from consideration during error modeling. MASQ error correction and read collapsing were used to generate consensus templates. Tumor-derived variant templates were identified by overlap with somatic variants identified in the patient’s tumor or by matching predefined loci.

#### Error rate estimation

Sequence context-specific error rates were estimated from control positions across all loci, excluding positions with recurrent germline or apparent mosaic variation. Both raw read error and MASQ-corrected error were computed. Error was stratified by sequence context and number of reads per template.

#### Significance testing

Two methods were used to simulate distributions of MASQ error counts for each patient sample, and computing p-values of observed tumor MASQ counts from the tails of these distributions. The first method assumed that error followed a Poisson distribution of which the parameter λ (mean error rate) was estimated for each sequence context. We then simulate error distributions in each sample using the actual contexts of the tumor variant loci and the count of germline templates for each locus.

Because errors may be governed by processes resulting in overly dispersed Poisson distributions, we also used a second nonparametric method that we call ‘phantom detection’. This method creates error count distributions by simulation: sampling loci randomly from all patients to create a fictional individual that matches an actual patient and actual tumor in coverage and variant context, then counting the phantom tumor variants (error count). We repeat this to create 10,000 phantom tumors for each actual tumor to obtain a distribution of error counts.

We match the fictional patient and fictional tumor to each actual patient and actual tumor, matching coverage and variant context, counting the total phantom tumor variants. We then repeat this in the tens of thousands obtaining a distribution of false counts.

#### ‘Estimating’ zeros

The failure to detect a tumor variant results in a count of zero. However, we know that the true value is probably not zero, merely below our limit of detection. Moreover, not all zeros are equal: a zero from an assay with a large assay volume is a ‘smaller’ zero than one from an assay where the volume was small. Many of our clinical correlations and displays are performed on a log scale and so zero is an unwelcomed value. We therefore replace zero in many instances with a positive value. This also enables us to ‘normalize’ all counts, even zeros, by volume and number of loci in an assay.

We have three different ways of doing this, and as it turns out, the correlations or statistical significance we observe, is not dependent on which method we use. In the first method, the ‘max’ method, we assume the count observed is 1/2. In the second method, the ‘min’ method, we assign a very small number such as 10^-2^ for the count. The third method, ‘estimated zero’, is based on the observation that the distribution of (counts/mL/locus) fit a truncated log normal distribution. We sum the tail of the distribution that would not be observed, and take its mean.

#### Statistical analyses

Cox proportional hazards models and Kaplan-Meier survival analysis were performed using the Survival R package^31,32^. Wilcoxon, t-test and Pearson and Spearman correlations were performed using base R functions^33^ (Supplementary Table 1).

#### Simulations

All simulations are based on a simulation unit where, given a set of conditions and a value for tumor genomes per mL, we simulate an outcome. Condition input variables are volume, a distribution of germline DNA amount, sequencing yield, and the number of loci and error rate. Observed outcome variables are the number of sample templates and error bar, the number of germline templates and an upper limit of error, and these same values expressed as genomes per ml based on the input conditions. To generate Figure 4, we simulated 41 possible outcomes based on 41 different input tumor genomes per mL for each panel. The distribution of germline DNA amount was a log-normal distribution with mean and variance estimated from the 60 pre– and post-surgery cfDNA samples. To generate Table 1, we ran 10,000 unit simulations for each cell in the table repeatedly in a binary search to estimate the minimum tumor concentration needed to detect 95% of samples under varying error rates, yield, and number of tumor specific variants assayed.

**Table 1.** Minimum tumor concentration that would be detected as significant (P,0.05) under specified conditions: loci (ranging from 10-1000) and error rate (ranging from 5×10^-5^ to 5×10^-7^) for 10% yield. Under our current conditions (highlighted in green), we can detect 0.17 genomes per mL confidently. Using fewer loci, such as one might have from candidate gene or whole exome sequencing (and without attention to sequence context), achieves a fourfold lower performance (highlighted in yellow). By jointly increasing the number of loci tenfold and decreasing the error rate tenfold (which as we will discuss is achievable), we can decrease the detection limit tenfold, to 0.017 genomes per mL as highlighted in blue. Simulations of these three scenarios in our range of tumor concentrations is displayed in **Figure 4A-D** (and Supplementary Tables 21-24) in the style of **Figure 1**. Increasing the yield to 50% significantly enhances the predicted ability to detect cancer genomes, particularly when assaying ≥300 loci.

| **genomes/mL detected at** |  | **10% yield** |  |  |  | **50% yield** |  |
| **num.loci** | **err.5e_5** | **err.5e_6** | **err.5e_7** |  | **err.5e_5** | **err.5e_6** | **err.5e_7** |
|---|---|---|---|---|---|---|---|
| 10 | 0.72 | 0.4 | 0.3 |  | 0.36 | 0.12 | 0.071 |
| 30 | 0.43 | 0.17 | 0.11 |  | 0.28 | 0.058 | 0.029 |
| 100 | 0.31 | 0.073 | 0.04 |  | 0.24 | 0.036 | 0.011 |
| 300 | 0.26 | 0.042 | 0.017 |  | 0.24 | 0.028 | 0.0059 |
| 1000 | 0.23 | 0.03 | 0.0074 |  | 0.22 | 0.024 | 0.0036 |

## Results

### Study Design and Data Tables

We enrolled 46 patients over a three-and-a-half-year period starting in late 2018 with histologically confirmed gynecologic malignancies, including 13 patients with ovarian and 33 with endometrial cancers. Clinical and pathological characteristics included tumor type, grade, stage, size, mismatch repair status, treatment history, and outcome as a function of days observed. Outcomes were judged to be NED (no evidence of disease), AWD (alive with disease) and DOD (died of disease). To assess disease status, patients were followed with routine physical examinations along with surveillance imaging, which could include computed tomography or positron emission tomography, followed by additional tests as medically warranted. Peripheral bloods were collected preoperatively for all patients, and all patients underwent primary surgical resection from which tumor tissue was obtained. In 14 patients, blood samples were obtained several weeks after surgery. Cell-free fractions were obtained from all blood draws. For some patients we collected pre-or post-surgical urine, enriched atypical blood cells and/or distal normal tissue. All of this information is summarized in Supplementary Table 2.

Paired whole genome sequencing (WGS) of tumor tissue and normal blood cells was performed to identify patient-specific cancer variants. From each tumor, we chose 30–35 genomic loci and designed primers to assess variants contained therein by MASQ (Supplementary Table 3). These selections were based on locus suitability: the proximity of the target variant to a restriction enzyme cut site, the absence of confounding flanking variants that would hamper mapping, and the uniqueness of the flanking sequence. These criteria were as previously disclosed in Moffitt et al.^19^.

Although the protocol for MASQ has been described before^19^, we recap its salient features here so that the reader can better understand the major data tables that are in the Supplement, from which almost all other tables and figures are drawn. In MASQ, the DNA template is cleaved and extended by sequence homology-guided elongation. The extension includes a universal primer and what we call ‘varietal tags’ or UMIs. Multiple first copies are then made from the elongated template. Subsequently additional copies are made with sequence-specific PCR primers. The varietal tags are used for identifying and counting copies derived from the same original molecule for modeling of sequence error and error filtering. In this study, we make a MASQ determination at a position if at least two derivatives of the original template, that is, two reads from the locus with the same varietal tag, agree at the same position.

Counts of each nucleotide at each position of initial templates comprise Supplementary Table 4. We refer to this table fondly as the ‘Monster’ table because it contains ∼1,000,000 rows: for every sample (∼150), for every locus (∼30), for every position in the templates (∼60), and the four possible nucleotides (4). From these counts, we tally MASQ reads and ‘sequence error’ used in other tables. In Supplementary Table 5, we tally the read, machine and MASQ errors (defined below) for each 192 possible variant triplet sequence contexts. Individual tumor variant count by sample are summarized in Supplementary Table 6. Finally, the total of the tumor variant counts and its significance, as well as volumes and amounts of starting material, are listed for each sample in Supplementary Table 7.

Most text figures are made from the first six supplementary data tables, with a smaller ‘companion’ table in the Supplement for each figure. The major results are found in Figure 1, as will be explained in the following.

**Figure 1.**
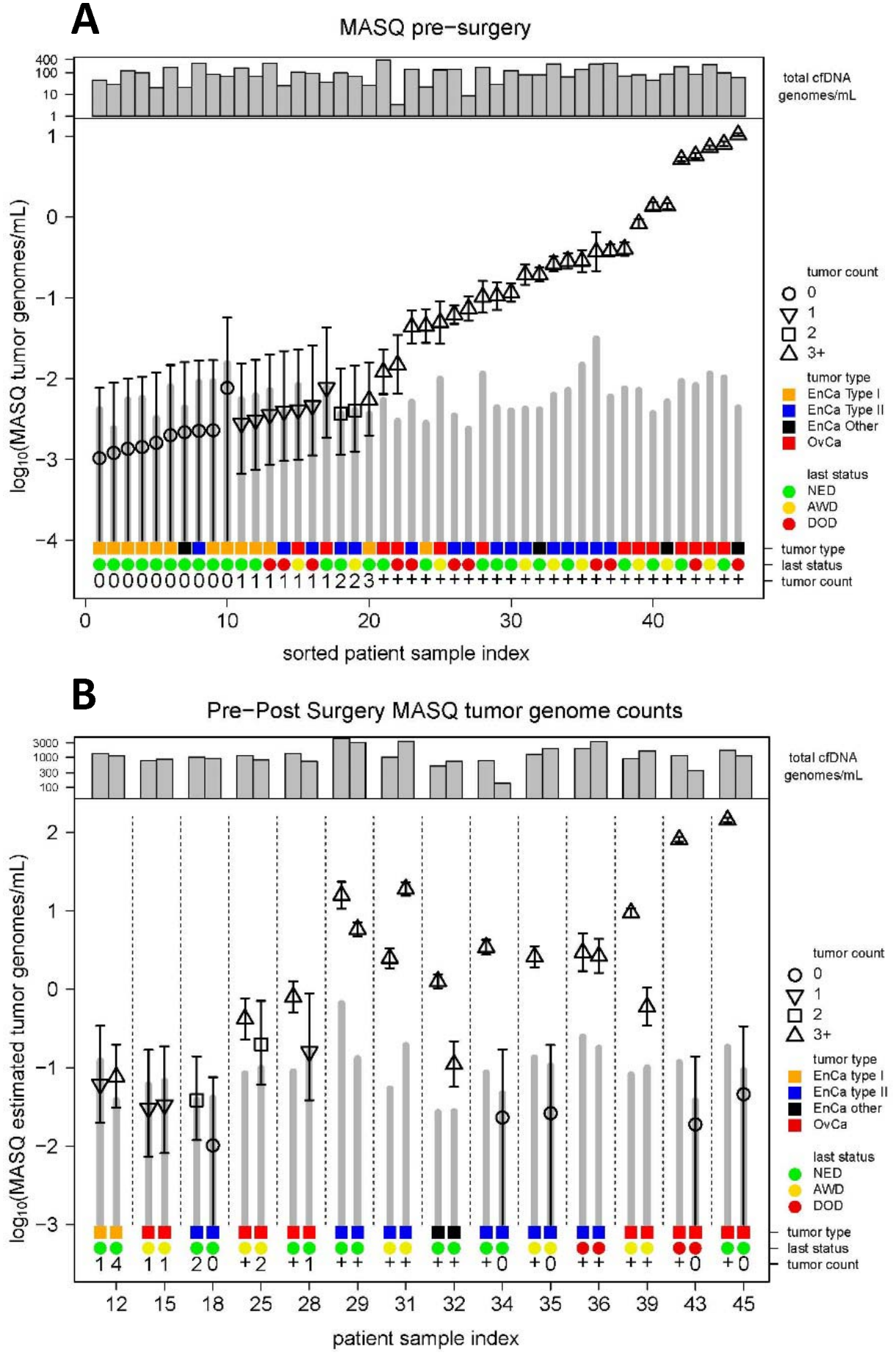
MASQ cell-free signal by sample. The cell-free tumor signals are plotted as symbols on the Y-axis on a log_10_ scale, with the patient index on the X-axis. Signal is derived as the count divided by the volume of blood assayed, divided by the number of loci assayed, and then converted into genomes per mL. The line bars bracketing each symbol are based on the 95% confidence interval of the count. Counts of zero are treated as if the count were 1/2. The grey bars represent the 95% range of false positives. Thus the values at or above the tops of these bars are statistically significant. The inset plot at the top indicates for each sample the total of all counts likewise expressed as genomes per mL. A) The 46 pre-surgical cfDNA samples are plotted in order of increasing tumor count, with ties broken by tumor genomes per mL, and the patients are indexed by that sorted order. Tumor type and last disease status are indicated by tracks at the bottom of the plot, as designated in the key. The tumor count is indicated by symbol shape and also by the count (from 0 to 3, and a plus sign for a greater count) at the bottom. B) The same type of data is provided for the 14 indicated patients before and after surgery.

### MASQ Performance

We previously used MASQ to count locus-specific template strands in high molecular weight DNA from cells, but we were uncertain how it would perform on shorter and possibly damaged DNA extracted from the cell-free fraction of blood^20^. We anticipated this by designing primers for templates ≤120 bp in size. We had two concerns: error and yield, which we examine in the next two sections.

#### Error

To measure error, we call a non-germline substitution at a position flanking the tumor variant an ‘error’ for the purposes of modeling. Positions corresponding to known germline polymorphisms or positions with recurrent non-germline substitutions, suggestive of mosaicism or alignment error, were excluded before error calculations and are denoted by ‘Flags’ in the Monster table. We distinguished between two key error rates: ‘read’ error and ‘MASQ’ error.

Read error refers to non-germline substitutions observed in mapped reads prior to any correction by read consensus. MASQ error refers to the error rate only when two or more reads show consensus for the same template.

MASQ error can be further stratified by the variant context (Figure 2A-B, Supplementary Tables 8 and 9). and this is very important to do. In our introductory publication on MASQ, we explored the 192 triplet sequence contexts^19^. In the present data set, we observe strikingly similar error rates for the specified contexts (Supplementary Table 7). However, given that present coverage is not as deep as our previous study, we show here (Figure 2A-B) a reduced set of 14 contexts. These are the twelve possible X to Y variants, with a split for C to T and G to A when the triplet context reflects a possibly high incidence of 5-methyl cytosine. In Figure 2A, we show these 14 context-specific error rates four ways: read error in blood cell-free DNA (bcf), MASQ error in blood cell-free DNA (bcf), MASQ error in distal normal tissue (dtn), and the MASQ error in blood cell DNA. The latter two provide a comparison between cell-free DNA and cellular DNA. For comparing MASQ error from different tissues, we consider only two reads per template (Figure 2A).

**Figure 2.**
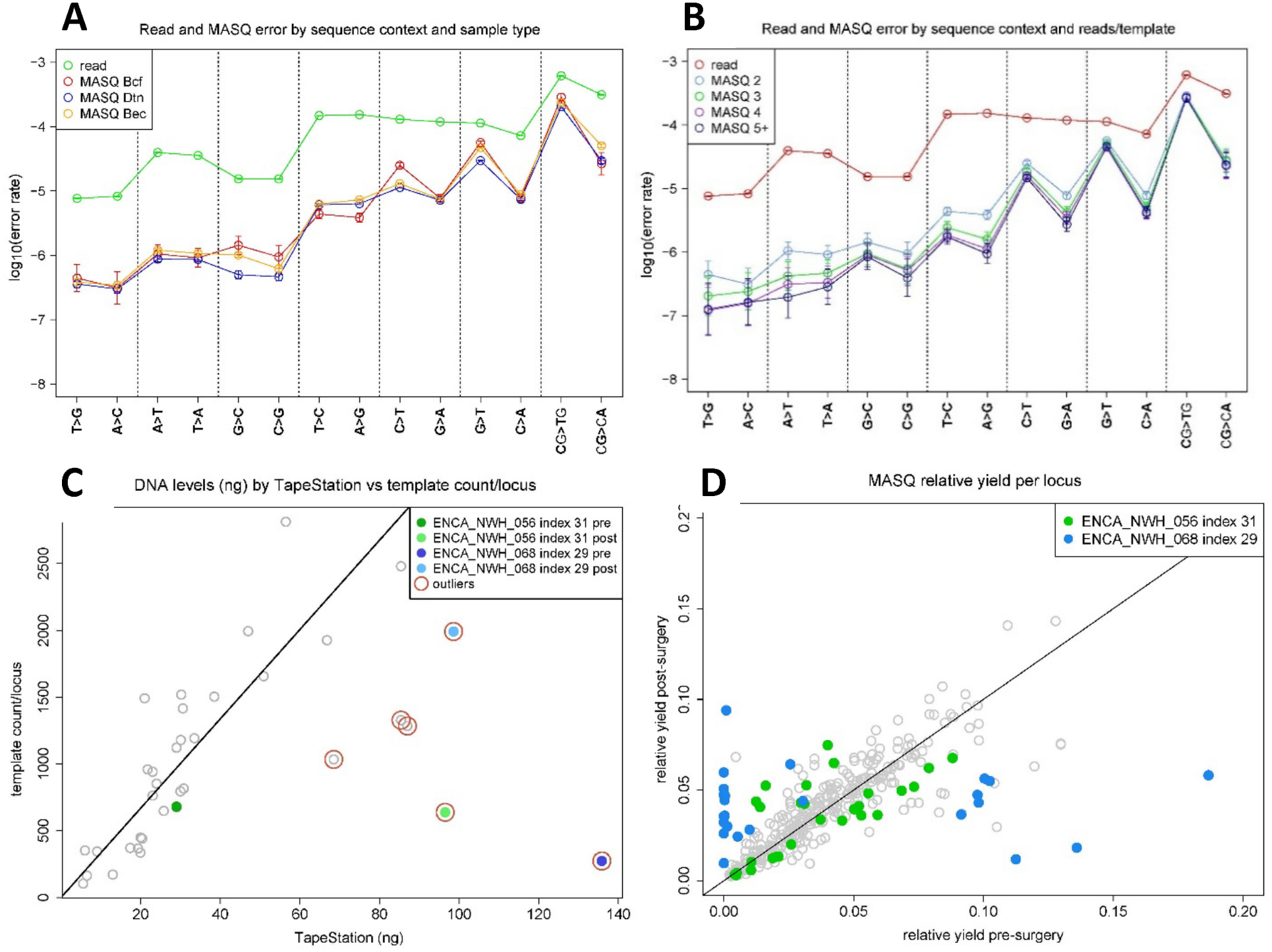
Performance characteristics for MASQ. Error is shown in A) and B), with base calling error rates are shown on a log scale. Rates can be divided into 12 ‘context’ pairs, from base X to (“>”) base Y. These are arranged, first, in complementary contexts, and, second, in the ascending error rate of the higher of the two complementary contexts. The C to T context is further subdivided into CG to TG and its complement CG to CA, due to the high mutation rate of methylated C found in the CpG dinucleotide. This gives a total of 14 contexts. A) MASQ error is displayed for three sample sources: blood cell-free, blood cells, and distal normal tissue. For comparison, read error, which is not filtered for sequence error by multiple-sequences, is shown in green. B) We use the same format, the contexts in the same order, to compare error in cfDNA as a function of the number of multiple reads per template used in error filtering: MASQ error, down-sampled to 2, 3 or 4 reads, and 5+. Read error is shown in red. DNA and MASQ yield are displayed respectively in C) and D). In C), we plot the mean template count per locus for each sample against the mass of DNA measured in that sample by TapeStation for the 37 samples for which we had data. All sample data points are gray circles except for two patients that appeared to have substantial tumor DNA post-surgery; index 29 (solid blue) and index 31 (solid green). The line represents the median slope of all points excluding the circled outliers. D) shows 1 point for each locus from each patient, showing the relative yield for each locus before surgery (x-axis) and after surgery (y-axis). Blue points represent the roughly half of loci that failed in the pre-surgery sample for patient index 29.

The MASQ error rates from different DNA sources, whether cellular or cell-free, are very similar, and typically orders of magnitude lower than read error. MASQ error rates, but not read error, vary markedly by context. For example, T→G and A→T show the lowest MASQ error, below 10^-6^, and approximately two orders of magnitude below read error. In contrast, C→T transitions, especially in CpG contexts, exhibit high MASQ error, ∼10^-4^, barely reduced compared to read error. We note that MASQ error rate, unlike read error, at these high error contexts do not match generally the complementary context. As we discuss later, this can be attributed to particular types of template damage, likely deamination of C and depurination of G, for which contexts are slightly higher for cell-free DNA.

#### Yield

We define yield as the proportion of original target templates in the input that are successfully counted during the MASQ procedure. Measuring DNA in a cell-free sample was initially problematic, and so therefore was estimating yield. We used two methods for measuring input: first, spectrophotometric (NanoDrop or ‘nano’); and then electrophoretic (TapeStation or ‘tape’). We previously used nano with high molecular weight DNA, but in the present study, nano gave us high concentrations that conflicted with the reports in the literature and did not correlate with total MASQ template count (Supplementary Figure 1A, Supplementary Table 10). We switched to tape about midway through the project, a method that had become preferred by other laboratories^21,22^. Omitting some outlier samples, measurement of total DNA correlated well with MASQ template count and was roughly linear (Figure 2C, Supplementary Table 11). The few samples where we used both ‘nano’ and ‘tape’ did not correlate well (Supplementary Figure 1B, Supplementary Table 12). Excluding outliers (points circled in red in Figure 2C) we estimated from ‘tape’ that total MASQ yield from cell-free DNA was about 10%, not too different from the yield we estimated from previous assays of high molecular weight DNA, which averaged 15%^19^.

In previous studies, we noted that not all loci had the same yield. In longitudinal studies where we follow a patient at different time points, we examined whether yields from given loci were reproducible. We had the opportunity to make such comparisons in fourteen patients (Figure 2D, Supplementary Table 13). In these we compared the relative template yield of loci from cell-free before and after surgery. With one sample as an exception, the relative yields from different loci in any given patient are comparable. In this exception, several loci failed to yield templates, and we observed a decreased overall yield (blue samples in Figure 2C and D).

### Quantifying Tumor Variants

#### Significance

We assess whether the observed counts of tumor variants exceed expectation from background error. This entails an assumption, namely that the error rates for given sequence contexts in tumor templates match the rates in the ‘normal’ template which make up the bulk of cell-free DNA. We do not have enough tumor templates to test this assumption, but the data we have do not contradict it (Supplementary Table 5).

We implemented two independent significance testing models: a Poisson model based on context error rates; and a non-parametric resampling method that we call ‘phantom detection’.

The Poisson model uses the sequence context error rate and coverage for each variant to create distributions of error counts for each sample. Phantom detection resamples from similar contexts and coverage (Methods). Both methods generate distributions of error counts, and the likelihood that the actual observed count occurs by chance, the p-value, is then determined from the tails of these distributions. Because we observe high error rates for C→T and for G→T, we exclude those tumor variant contexts to reduce noise.

Every observed actual count is evaluated by each of the two methods (Supplementary Figure 2, Supplementary Table 14). Each point in the scatter plot represents an observed count, colored by its magnitude (0, 1, 2, 3+). On the Y-axis is its p-value from the Poisson model, and on the X-axis is its p-value from phantom detection. There is excellent correlation between the two methods, from which we conclude that the Poisson model is suitable for analysis of this type of data. If we consider an observation with a p-value threshold of 0.05 to be a significant count, then all positive tumor counts from blood-cell free exceeding one are considered significant.

Only four of nine counts of exactly one have p-values 0.05 or lower, but all have p-values 0.25 or lower, that is, they are borderline.

#### Imputing Zero

To analyze associations between MASQ counts and clinical properties we often use the logarithm of count, and the zeros in the data present obstacles. As described in the Methods, we use three different imputation methods to assign a positive value where a zero was observed— *max zero*, *extrapolated zero*, and *min zero*—to reflect different possible interpretations of detection sensitivity at the zero-count boundary. Statistical results are fairly robust with all three, but for simplicity we show the results for *max zero*, where we postulate a count of 0.5.

#### Tumor Genomes per mL

While statistical testing enables a sample to be called ‘detected’ or not, we also aim to correlate and compare the abundance of signal with the clinical variables. We do this by computing ‘observed’ tumor genomes per mL, the total original template counts divided by the number of loci and the sample volume analyzed. To obtain a sense of the ‘actual’ tumor genomes per mL, we would need to further divide by yield. We do not have a good estimate of yield per sample, but when needed we estimate this as a uniform 10%. We do this for the zeros as well, producing a sorted magnitude on the zeros based on opportunity (volume and number of loci).

### Clinical Correlations

We display count data for each of the 46 patient pre-surgical samples (Figure 1A, Supplementary Table 15). Because we have no measure of yield for half of these patients, we show the results as the computations on tumor variant count, assuming a uniform yield of 10%, in sorted order, normalized by “opportunity”: the number of loci and mL of blood analyzed. Ties are broken by opportunity. We impute a positive value to counts of zero using the ‘max zero’ method described above. The figure displays for each sample the 95% confidence interval for the level, based on the count as a random draw from a Poisson distribution (Methods). The figure also displays the 95% upper limit of count due to sequence error calculated from the observed number of original templates in each sample, as the top of the grey bar (Methods). Thus, when the data point is at the top or above the grey bar, it is considered statistically significant. The type of cancer, patient outcome and actual low digit counts are designated below the X-axis in each case.

#### Predicting Outcome from Levels at Presentation

Overall, before surgery, of the 46 patients sampled, 29 had counts of 2 or more, all of which are considered significantly detected. There were 10 patients that had zero counts, and 7 with a count of one. Of those 7, all had at least borderline statistical significance.

Two statistically significant biological observations are present in the sorted plot (Figure 1A). both arising from the samples with no observed tumor count. First, detectable levels are a function of tumor type. The same data are shown as violin plots on a log scale using the max zero (Figure 3A, Supplementary Table 16). Clearly the distribution of levels of type I endometrial cancers are different from the distributions of either type II or ovarian cancers.

**Figure 3.**
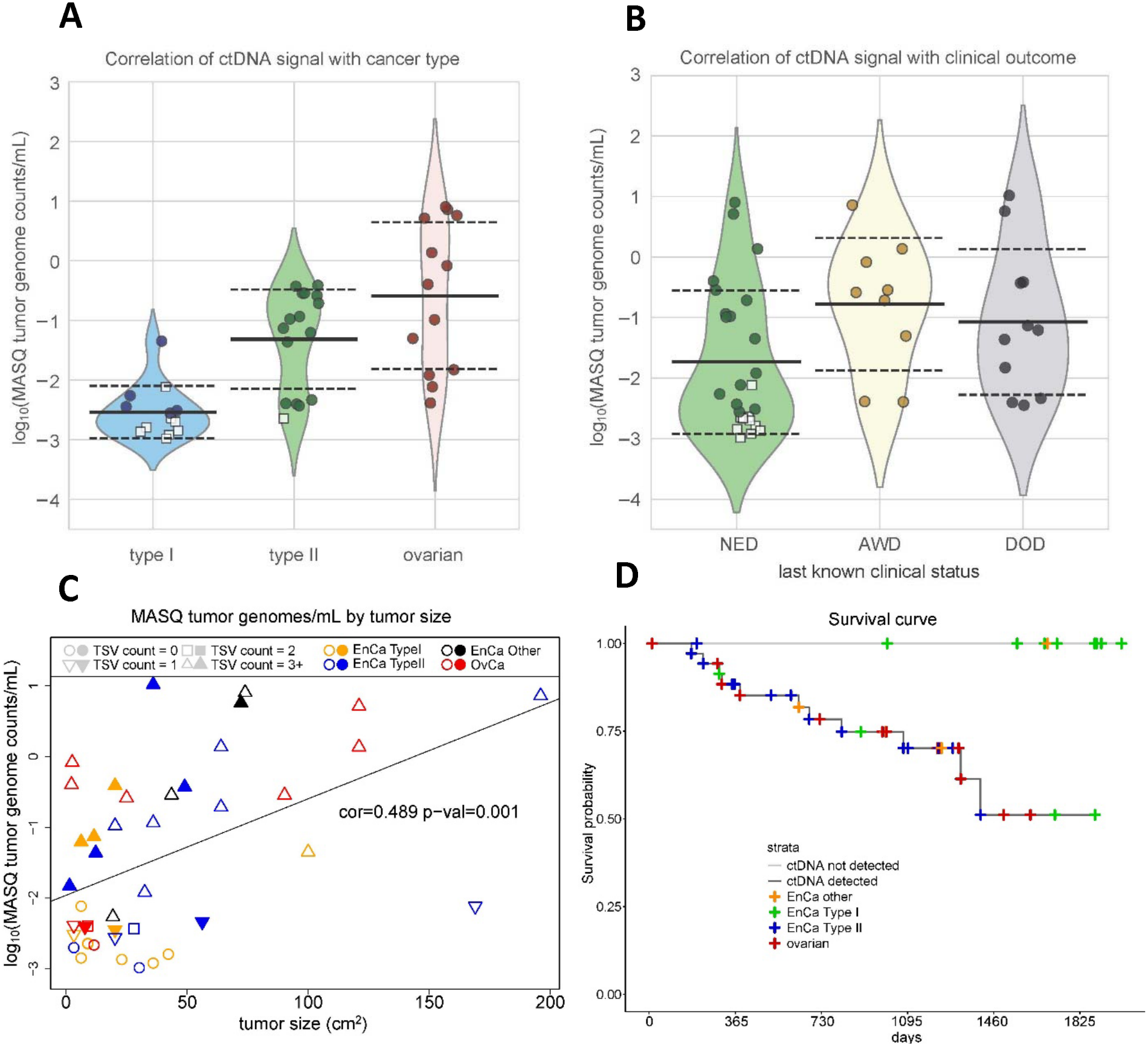
Biological correlates of ctDNA signal. A) Tumor genomes observed per mL are plotted for pre-surgery cfDNA samples, grouped by cancer type, type I and type II endometrial cancers, and ovarian cancer.. Solid horizontal lines are means; dashed horizontal lines are plus or minus one standard deviation. Samples with a tumor template count of zero are plotted with white squares and an assigned count of 0.5, converted to tumor genomes per mL. B) Tumor genomes per ml are plotted as in A, but now grouped by last known clinical status, NED (no evidence of disease), AWD (alive with disease) and DOD (died of disease). C) Tumor genomes per mL are plotted by tumor size, as estimated by surface area (square of diameter). Shapes correspond to tumor template count, with filled shapes indicating “dead of disease” as last status. The best linear fit is plotted as a black solid line. D) Kaplan-Meier plot with samples colored by cancer type and split into 2 groups, with and without tumor DNA variants detected at any level.

**Figure 4.**
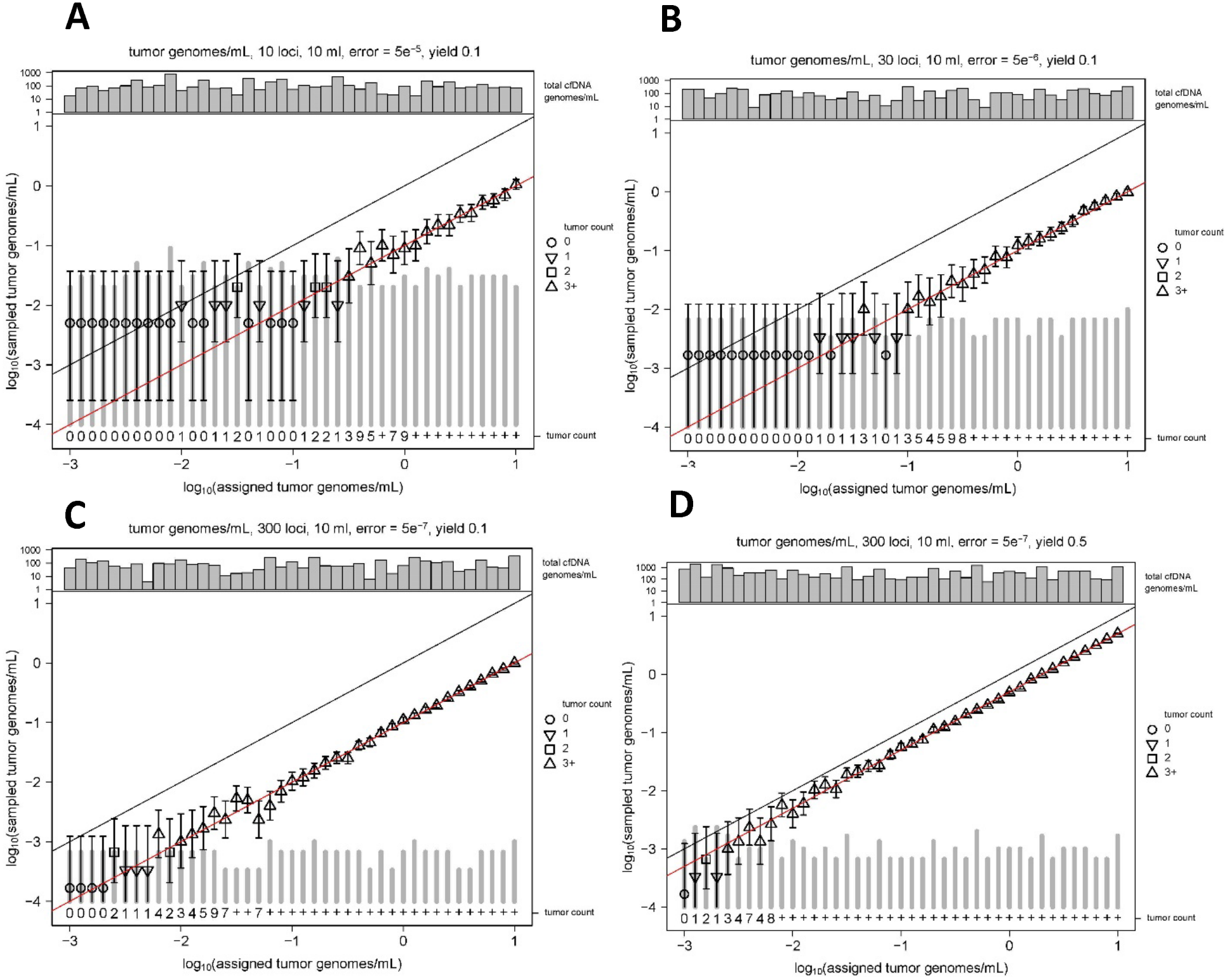
Simulated MASQ outcomes under varying conditions. We show the results of A) 10 loci with an error rate of 5×10^-5^, B) 30 loci with an error rate of 5×10^-6^, C) 300 loci with an error rate of 5×10^-7^, each with a yield of 10%, and D) 300 loci with an error rate of 5×10^-7^ and a yield of 50%, respectively. In all four panels, 41 samples are simulated with uniformly spaced tumor genomes per ml on a log scale from 10^-3^ to 10 tumor genomes per mL. A single example of simulated output as tumor genomes per mL from each condition is plotted on the y-axis (Materials & Methods). The diagonal black line is the expected outcome from 100% yield and the red line is the expected outcome assuming the simulated yield of 10% or 50%. The numbers at the bottom are the sampled tumor counts with a “+” for counts >9. The tops of the vertical gray bars are the lowest significant tumor count converted to genomes per mL. The plotted points have error bars as described (Materials & Methods). The bar plot at the top indicates the simulated total cfDNA amount sampled from a log-normal distribution with mean and variance estimated from the pre– and post-surgery cfDNA samples.

Nearly all the samples with zero count are in the type I group with a p-val of p=0.0001 (8 in 13 in type I and 1 in 29 in type II and ovarian) by Fisher Exact. Moreover, the distributions are distinct using a Wilcoxon rank sum test: ovarian vs. endometrial (p=0.0045) and endometrial cancers type I vs. type II (p=0.00025). Endometrial type II and ovarian are not statistically distinct by this statistic (p=0.08)

Second, we can see in the sorted plot (Figure 1A) that the patients with zero observed counts had better outcomes. A Kaplan-Meier plot of the data is shown (Figure 3D, Supplementary Table 17). To assess this more comprehensively, we compared ctDNA levels with three outcomes: DOD, dead of disease, AWD, alive with disease, and NED, no evidence of disease, displayed as violin plots on a log scale with max zero (Figure 3B). Again, the NED category was exceptional in that all observed zeros were in that category, with a Fisher exact p-value of p=0.002 (10 in 26 in NED and 0 in 20 in AWD and DOD). However, excluding observed zeros, no significant difference in ctDNA levels could be seen between any groupings using a Wilcoxon test.

To corroborate these results, we used Cox proportional hazard modelling of overall survival time as a function of ctDNA signal (Supplementary Table 18). We repeated the analysis using three different estimators of undetectable ctDNA: max zero, estimated zero, and min zero. Two of the three methods yielded significant associations with survival (p<0.05); the third (max zero) approached significance (p=0.06). These results support a robust link between higher ctDNA burden at presentation and shorter overall survival. But when we restricted CoxPH modeling to only those patients with positive count, the ctDNA level was no longer significantly associated with survival. The discriminatory power in the full cohort derives entirely from those samples with no detectable ctDNA.

We explored several other variables, and report here three: age upon presentation, the linear dimension L of the tumor, and the tumor cellularity of the primary. In the second case, we explored L squared as a proxy for surface area. In the third, we used the mean tumor allele frequency as a proxy for cellularity. None of these were significant predictors of survival (Supplementary Table 1). ctDNA levels correlated with tumor size (Figure 3C, Supplementary Table 19, p-value 0.001) but not cellularity (p-value 0.72) or age (p-value 0.76).

#### Response to Surgery

We evaluated changes in ctDNA burden before and after (3-8 weeks) surgery in 14 patients (Figure 1B, Supplementary Table 20). For this group we had reliable measurements of the initial cell-free DNA and thus could compute the yield from each sample and locus, adjusting the counts accordingly (Methods). For five patients (index cases 12, 15, 18, 25 and 28), we had little signal upon presentation or following surgery, so we cannot judge whether the levels decreased upon removal of the tumor. In seven of the remaining nine cases (index cases 29, 32, 34, 35, 39, 43 and 45) high initial levels clearly diminished and became undetectable in four (34, 35, 43, and 45). But in three cases (29, 32, 39) significant signal remained following surgery. And in the remaining two patients (31 and 36) with high levels prior to surgery continued to have high levels, one even increasing.

The sample size is too small to draw any general conclusion about response to surgery and outcome. There are however two notable ovarian cancer patients (43 and 45) with very high levels of ctDNA before surgery, and for each ctDNA levels became undetectable following surgery, dropping three orders of magnitude. Yet one (45) survived with no evidence of disease (988 days) and one (43) died of disease (308 days). The companion table for Figure 1B (Supplementary Table 20) contains the relevant data.

#### Parameters of Performance

From first principles, sensitivity will be a function of number of tumor counts and error counts. The former will be a function of the number of loci examined and the yield per locus, the latter a function of those two and also the error rate. With our present number of loci, lowering the error rate further has minimal benefit. Counts of one are already sometimes significant, and binomial sampling limits detection. On the other hand, if we increase tumor counts by increasing number of loci or yield, the amount of germline DNA also increases, and the error rate could be important. To explore how these factors influence sensitivity we conducted simulations.

The data from our study allow us to write code simulating performance. We designed code that would generate tumor and germline counts for a sample under specified conditions (a distribution of germline DNA concentration per ml, the number of loci being assayed, the yield per locus, the error rate, the sampled blood volume) for each given tumor genome concentration. From the counts we determine if the tumor variants are significantly detected (see the Methods for further details).

## Discussion

We designed this clinical study to ask several questions. (1) The first was: can MASQ, a powerful method for detecting residual leukemic cells work on circulating cell-free tumor DNA (ctDNA)? Answered in the positive, we next sought answers to the following questions as they pertain to gynecological cancers, which span a wide range of aggressivity from indolent type I endometrial to highly malignant ovarian cancers. (2) How frequently and in what amounts can the tumor genome be detected in blood upon presentation? (3) To what extent can we predict clinical outcome from ctDNA levels measured at presentation? (4) How do levels change following surgery? Our studies provide some answers, which can help shape our theories of cancer. They also point to the need for assays with improved sensitivity.

### MASQ works on cell-free DNA

MASQ is a detection system designed for counting tumor sequence variants in populations of cells. Its critical properties are: it is locus and template strand-specific; it can observe at least thirty loci at a time; and it works by attaching counting tags to each original template and makes multiple linear copies of each designated template. We achieve an error rate that ranges from below 10^-6^ to 10^-3^, which is highly dependent on the variant sequence context. It was initially designed to detect cancer cells in blood, and first tasked to measure minimal residual disease in leukemia. The unknown factor in applying MASQ to cell-free ctDNA was the consequence of short fragment lengths and possible template damage. Fortunately, MASQ works comparably whether the DNA source is cellular or cell-free from blood (or urine), with similar yields, on the order of 10%, and with nearly identical sequence context error rates.

### MASQ detects signal in the aggressive cancer types

We observe positive counts in 36/46 presurgical samples, which break down into statistically distinct distributions: 5/13 for the relatively benign type I endometrial cancer, 18/20 for the remaining endometrial cancers, the majority of which are highly malignant type II, and 13/13 for ovarian cancer. With the number of loci chosen (∼30) and volumes of blood analyzed (∼10 mL), the total variant counts that exceed one from a patient are judged as statistically significant, while counts of one are generally of borderline significance. The proportion of samples with significant counts in cf DNA exceed the previously published proportions for gynecological cancers^11–16^.

From the counts, volumes and number of loci we compute concentration ranges of 10^-2^ to 10 cancer genomes per mL. With an estimated yield of 10%, the inferred actual concentrations would be ten times those numbers, spanning three orders of magnitude. At its highest proportion, the tumor genome comprises nearly 20% of the cell-free DNA, and at its lowest proportion for a significant count, 0.001%, spanning four orders of magnitude.

No patient (10/10) with undetectable circulating tumor genome prior to surgery died from their cancer or even had evidence of disease following surgery, whereas 11/36 of the others died from their cancer and 9/25 who remained alive had evidence of present disease. The significance of this finding was confirmed by multiple statistical tests, including ones that incorporate postsurgical observation time. Perhaps not surprisingly, 8/10 zero count observations were from the relatively benign type I endometrial cancer. On the other hand, when excluding the zeros, there was no correlation between count and outcome.

These results are not fully satisfying because low single digit positive counts could easily have been sampled as zeros through sampling error, and in fact two patients with counts of one died. Thus, the clinical significance of count is fragile. Although from our reading of the literature, our method is the most sensitive currently available, it is insufficiently sensitive in the critical range that might fully distinguish cancers of low risk from those of high risk.

At present, our tool confirms the predictions made from histopathological classification of gynecological cancer and thus holds promise for outcome prediction with less well characterized malignancies. We speculate that the biological connection between a relatively benign histological type and low ctDNA counts might be attributable to at least two factors. The first comes from the observation that type I endometrial cancers have a low mitotic index. Given the slow growth of almost all tumors relative to their cellular replication rate, the rate of cell death should correlate to the mitotic index, and cell death should correlate with measurable ctDNA count. The second may be that ctDNA often comes from disseminated cancer cells, a continuous process in cancer that is more common in those of higher malignancy. But some cancers may shed rarely. We relate this idea to the next set of postsurgical observations.

### Surgery reduces but does not eliminate signal

We had far fewer opportunities to observe changes in ctDNA levels following surgery, but the results surprised us. Fundamentally, levels following surgery had no predictive value. While levels significantly diminished in 7 of 14 cases, levels were still detectable in 9 of 14 cases, many weeks following surgery. Levels even appeared to increase in one case. Yet of the 14 patients only two died of their disease during the nearly three-year observation period. The persistence of ctDNA signal following surgery suggests that even when localized tumor is removed, diseased cells often remain in the body for months, perhaps in a disseminated form with low likelihood of successfully seeding new growth. A million cells with a half-life measured in months, and a serum half-life of 2 hours^23,24^ would contribute to a final ctDNA level of about 1 genome per mL. If we are right, such cells might be major contributors to ctDNA signal before surgery.

Strikingly, two cases of ovarian cancer each presented with very high ctDNA levels that became undetectable following surgery. One is still alive (32 months with no evidence of disease following surgery), while the other soon succumbed (10 months after surgery). We assume that in the latter case the levels began to increase over time, while in the other case they remained low. To resolve such cases and undoubtedly many others like them, we require both higher sensitivity of detection and more longitudinal follow-up.

### Performance

#### Comparison to a widely used clinical tool

The dynamic range of our method, the ratio of the highest observed tumor concentration to the lowest, is on the order of three orders of magnitude, four orders relative to the germline concentration. It is difficult to compare these to other methods because (1) they are too numerous; (2) few if any report the tumor concentration as a standard unit such as genomes per ml: and (3) few provide an explicit error model.

The most commonly used tumor variant detector for cell-free DNA is the Signatera assay from Natera. Their current assay uses 16 loci and reports as positive when as few as 2 or more loci give signal above background without specifying precisely how such determination of significance is made, nor reporting on what we call ‘yield’, which enables an explicit concentration. We use thirty loci and report a count only if the sum from those counts is significantly more than would arise by error. We can, however, approximate the method of Signatera, and ask how many samples before or after surgery would be reported as “positive” using that method. Instead of seeking two or more positive loci, we require three, as MASQ utilizes 30 loci. The answer can be inferred from Figure 1A and B: 11 of the 36 positives prior to surgery would not have been detected, and 2 of 10 post-surgical positives would not have been detected. But this assumes that yield and error rates of the two methods are equivalent.

#### Improving sensitivity

In any event, as we discuss, we believe even our present method does not have sufficient sensitivity for routine clinical applications. Sensitivity of detection depends on error rate, number of loci assayed, and yield. To explore this with precision, we wrote code to simulate performance, and showed that improving error rate tenfold combined with increasing numbers of loci by tenfold will result in about a tenfold increase in sensitivity. We now address some of the underlying technical issues regarding sensitivity.

##### Yield

Improving yield will improve counts. MASQ requires template tagging for error correction and counting. The various steps along the way result in an average template yield on the order of 10%. Our present version of MASQ combines tagging and enrichment in a single step by hybrid guided elongation, but work in progress indicates that separating tagging and enrichment can allow each to be separately optimized.

##### Error rates

MASQ error rate is far below read error rate, but even the MASQ error is related to sequence context. Moreover, these contexts are not always complementary, at least partly as the result of damaged templates. Deamination of C or depurination of G causes those positions to be read as T, as has been shown in many studies, and this damage appears somewhat higher in blood cell-free DNA. Choosing the right contexts, we achieve error rates below 5×10^-6^. Using some new protocols under development, this can be lowered another tenfold. Further error reduction, which we do not think is needed, might be achieved using enzymes that degrade damaged templates, particularly those with abasic sites.

##### Number of loci

Increasing the number of variants assayed increases count. Almost all cancers will have in excess of one thousand variants, many with the desired sequence context. MASQ can process at least 30 loci at a time, and our current protocol will not scale by an order of magnitude. But in preliminary experiments we can readily assay up to 500 loci using straightforward hybrid selection.

## Conclusions

The ability to measure residual disease in blood with longitudinal studies could answer fundamental clinical questions. Does surgery or other treatment remove all of the disease, or does some remain? If some remains, are levels dropping over time? Is the patient in a stable state with respect to disease? Do certain lifestyles, treatments or medications affect that balance? Do increasing ctDNA levels in a patient who was formerly in remission signify relapse? Will earlier intervention during relapse save lives?

It seems obvious that circulating tumor genome measurements may be useful in predicting outcome and following progression of disease. But our studies show that a more sensitive assay is required, not merely to detect presence but also to observe trends in concentration over time. Although our current MASQ method successfully detects ctDNA in approximately 80% of patients in this diverse cohort, this proportion undoubtedly reflects limits in the sensitivity of the method. Several patients had a variant count of one, and many had low single digit counts. Moreover, detecting trends in a patient will require higher counts, less subject to binomial sampling variation. Only 25% of patients had counts of ten or higher.

Measuring ctDNA is already used widely in clinical medicine to guide therapeutic decisions^17,25–29^, but clearly a more sensitive tool is needed that can reliably report the amount in the blood as genomes per mL and can follow patients longitudinally. Such a tool could be used more widely to assess which cancer patients could be safely watched and which need life changing therapies, for detecting early relapses in patients who have been in remission, and more generally for monitoring what life incidentals can change cancer load. We estimate that our current method is nearly an order of magnitude more sensitive than commonly used tests, yet we still judge it to be an insufficient instrument for these applications. The straightforward path is to increase the number of cancer variant loci that are monitored, decrease error rate or increase yield per locus. These are achievable, and we hope in ongoing work that a method ten times more powerful is soon achievable.

## Supporting information

Supplement Guide

## Data Availability

All data produced in the present work are contained in the manuscript.

## Declarations

All patients who participated in this study were consented at Northwell Health. The study was reviewed and approved by the Cold Spring Harbor Laboratory IRB (IRB-14-025). Ethics approval and patient consent to participate was obtained by the Zucker School of Medicine at Hofstra/Northwell.

All authors consent to the publication of this work.

All data will be made publicly available upon publication. The authors declare no competing interests.

This work was supported by awards from the Simons Foundation (SFI-FD-LS-0001676) and Northwell Health (6043).

## Acknowledgements

We thank A. Runnels and from the New York Genome Center for Illumina sequencing assistance, and M.A. Green, S. Chin, B. Gibbs, A. Tagani and A. Kapedani from the Clinical Research Team in the Department of Obstetrics and Gynecology, Zucker School of Medicine at Hofstra/Northwell for sample collections and clinical information assistance. Additionally, we extend our gratitude to S. Fox, C. Valente, M. Heywood, K. Quinn, J. Jacob, B. M. Weil and M. Ryan from the Biobanking/Anatomic Pathology Team in the Northwell Health Biospecimen Repository (NHBR) in the Northwell Health Cancer Institute for sample transfer and pathological information assistance. R. Kandasamy and K. Ye provided helpful comments on the manuscript.

