## Supplement Guide for "Assessing levels of circulating tumor genome in gynecological cancers"

### Supplementary Data Guide

#### Supplementary Figures are provided in .pdf format, and Supplementary Tables are available as .xlsx files.

##### Figures

Supplementary Figure 1: Input DNA mass measured by spectrophotometric and electrophoretic techniques

Supplementary Figure 2: Comparison of significance testing models

##### Tables

Supplementary Table 1: Patient Data

Supplementary Table 2: Variant Loci

Supplementary Table 3: ‘Sample-Position’

Supplementary Table 4: Context Error

Supplementary Table 5: Variant Count by Tumor

Supplementary Table 6: Sample Summary

Supplementary Table 7: Figure 1A companion

Supplementary Table 8: Figure 1B companion

Supplementary Table 9: Figure 2A companion

Supplementary Table 10: Figure 2B companion

Supplementary Table 11: Supplementary Figure 1A companion

Supplementary Table 12: Figure 2C companion

Supplementary Table 13: Supplementary Figure 1B companion

Supplementary Table 14: Figure 2D companion

Supplementary Table 15: Supplementary Figure 2 companion

Supplementary Table 16: Figure 3A-B companion

Supplementary Table 17: Figure 3D companion

Supplementary Table 18: Cox proportional hazard modelling of overall survival time

Supplementary Table 19: Wilcoxon rank sum and t-test pairwise comparison

Supplementary Table 20: Figure 3C companion

Supplementary Table 21: Figure 4A companion

Supplementary Table 22: Figure 4B companion

Supplementary Table 23: Figure 4C companion

Supplementary Table 24: Figure 4D companion
