## Supplemental Figure 1 for "Assessing levels of circulating tumor genome in gynecological cancers"

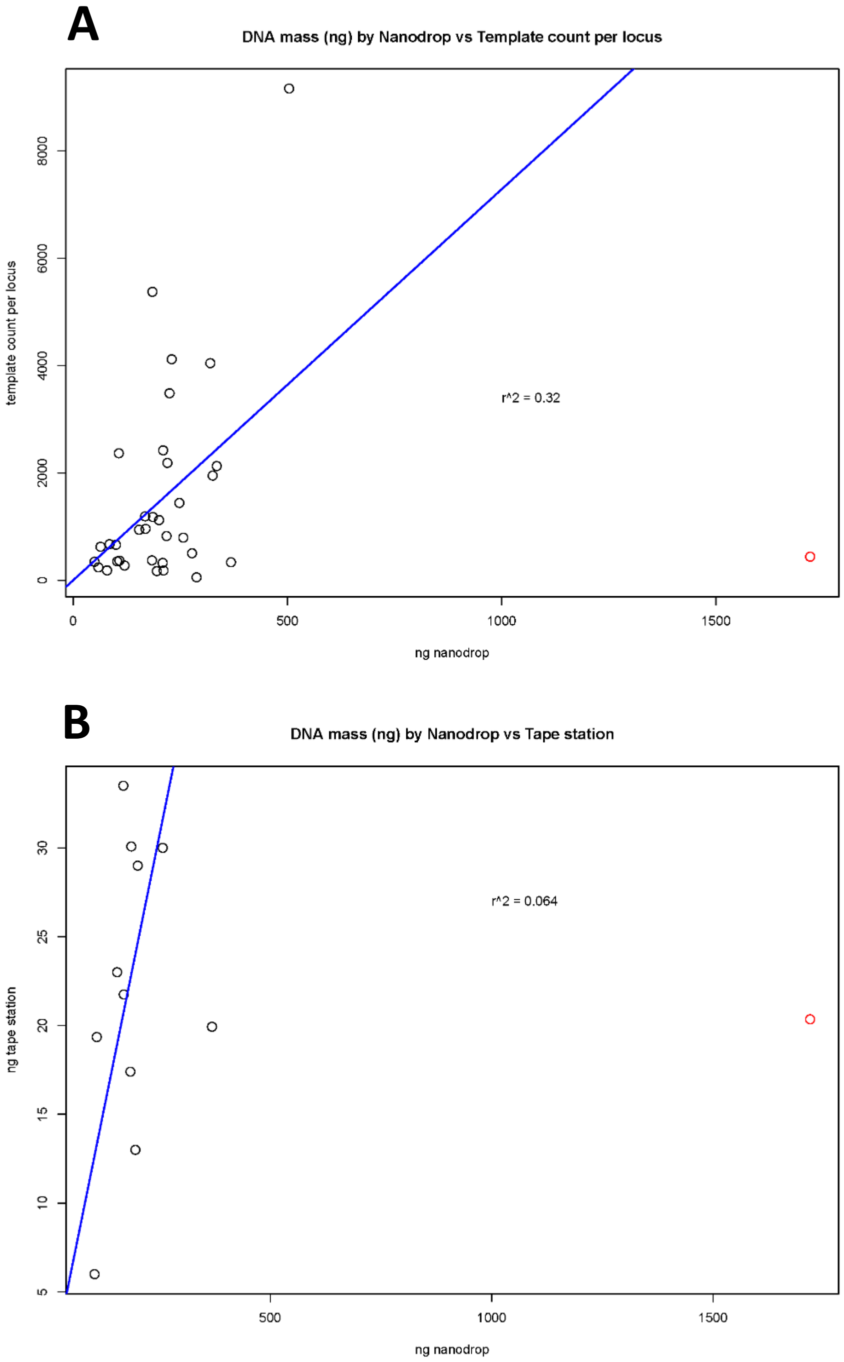


**Supplementary Figure 1. Input DNA mass measured by spectrophotometric and electrophoretic techniques.** We used two methods for measuring input: first spectrophotometric (NanoDrop or ‘nano’), and then switched to electrophoretic (TapeStation or ‘tape’). Outliers are indicated by red circles. **A)** Input DNA concentration was initially measured via ‘nano,’ which yielded high concentrations that did not correlate well with the total MASQ template count. After switching to ‘tape,’ much better correlation between input DNA concentration and MASQ templates was seen (Figure 2C). **B)** When the two methods were compared, correlation was poor.
