## Supplemental Figure 2 for "Assessing levels of circulating tumor genome in gynecological cancers"

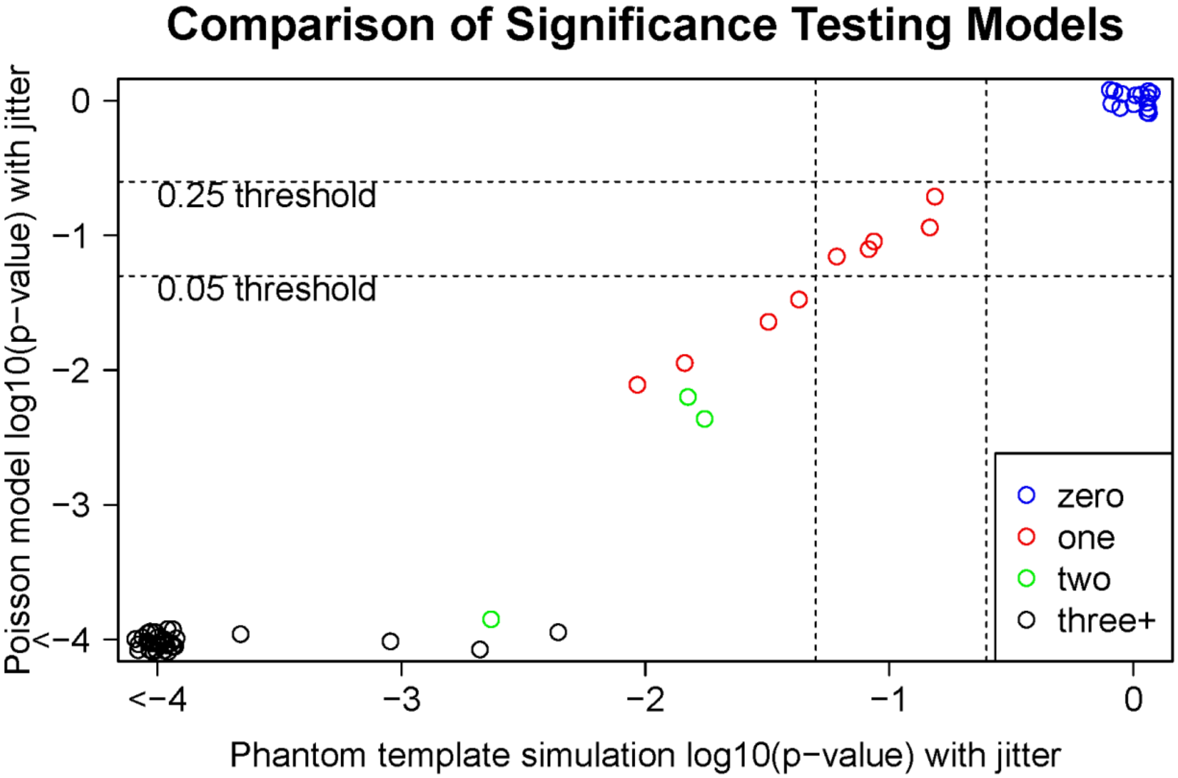


**Supplementary Figure 2. Comparison of significance testing models.** Every observed actual count is evaluated both by the Poisson model and phantom detection. Each point in the scatter plot represents an observed count, colored by its magnitude (0, 1, 2, 3+). The p-value from the Poisson model is plotted on the Y-axis, whereas the p-value from phantom detection is plotted on the X-axis. There is excellent correlation between the two methods, from which we conclude that the Poisson model is suitable for analysis of this type of data. The term “jitter” used here refers to random positional shifting of closely overlapping data points on the scatterplot to aid in visualization.
